# Are children being left behind? Age-specific disparities in tuberculosis treatment coverage in the Republic of the Congo and the WHO African Region

**DOI:** 10.64898/2026.12.17.26370796

**Authors:** Esthel Lee Presley Bemba, Aymard Pierre Oko, Franck Hardain Okemba Okombi, Axhel Ronan Malonga Miafouna, Armel Batchi-Bouyou, Darius Eryx Mbou Essie, Marguyvonne Hornelie Loksley Ginnella, Rany Eba-Gakabe

## Abstract

National tuberculosis (TB) programmes are usually assessed with all-age indicators, which may hide gaps in children. We assessed whether TB treatment coverage in children differs from that in adults in the Republic of the Congo and across the WHO African Region. We conducted an ecological analysis of public WHO data released with the 2026 Global TB Report, comparing 2025 notifications with WHO age-specific incidence estimates for children (0–14 years) and adults (≥15 years) in Congo and in 39 of the 47 African Region countries. We also described paediatric notifications in Congo from 2016 to 2025. In 2025, Congo notified 1,410 children against a WHO point estimate of 2,400 incident cases (95% uncertainty interval 390–4,300), an estimated coverage of 59%, compared with 72% in adults. Across 39 African countries, point estimates of paediatric coverage were below adult coverage in 33 (85%; median difference −27 percentage points; sign test p < 0.001), median paediatric coverage was 48% (interquartile range 37–65%), and none of the 39 included countries reached 90% estimated paediatric coverage. These findings were consistent across five sensitivity analyses (lower paediatric coverage in 80–87% of countries). Paediatric coverage was not clearly associated with adult coverage (Spearman ρ 0.04; 95% CI −0.30 to 0.37). In Congo, total notifications rose by 28% between 2016 and 2024 while paediatric notifications did not increase (1,093 vs 1,053); under-five notifications then doubled in 2025. Based on WHO estimates, around four in ten incident paediatric TB cases in Congo were potentially not notified in 2025, with substantial uncertainty, and children lagged behind adults in most African countries. National progress in TB control does not guarantee equivalent progress for children: programme evaluation should go beyond national averages and include age-specific indicators.

## Introduction

Tuberculosis (TB) in children is preventable and curable, yet it remains a major infectious cause of death in childhood [1, 2]. Children aged under 15 years account for about one in eight incident TB cases worldwide [1], and most childhood TB deaths occur in children who were never diagnosed or treated [2]. Young children progress quickly from infection to disease and are at highest risk of disseminated and meningeal forms [3, 4].

Children are also the hardest group to diagnose. Disease is often paucibacillary, young children cannot produce sputum, and symptoms overlap with pneumonia, HIV-related illness and malnutrition [5]. Modelling studies estimate that a large share of children with TB are never diagnosed or never reported, with the largest gaps in the youngest children [6, 7]. Child-adapted approaches, such as treatment decision algorithms, stool-based molecular testing and systematic contact investigation, are now recommended by WHO [5, 8–10].

In 2023, the United Nations High-Level Meeting (UNHLM) on TB committed countries to reach 90% coverage of TB treatment by 2027, explicitly including children [11]. Progress towards this target is usually tracked with all-age treatment coverage, the ratio of notified cases to estimated incidence [1].

All-age indicators can be misleading. Children represent a small share of notifications, so a programme can improve its overall coverage while children are left behind. The extent to which national averages mask age-specific gaps has rarely been examined across countries. Since WHO now publishes age- and sex-specific incidence estimates for each country, this question can be addressed directly [1, 12].

The Republic of the Congo (hereafter Congo) is a Central African country of about 6.5 million people with a high TB incidence, around 320 per 100,000 population in 2025 [1]. All-age treatment coverage has improved over the past decade, but no study has assessed whether children benefited. Our objectives were (i) to estimate paediatric TB treatment coverage in Congo in 2025 by age group and sex; (ii) to compare paediatric and adult treatment coverage across the WHO African Region and assess their association at the country level; (iii) to describe trends in observed paediatric notifications in Congo from 2016 to 2025; and (iv) to describe programme indicators related to paediatric TB.

## Materials and methods

### Study design

We conducted an ecological analysis of national surveillance data and modelled estimates. The analyses were organised in three levels of evidence. Primary analyses used 2025 data only, for which WHO publishes age-specific incidence estimates. Secondary analyses described observed notifications in Congo over 2016–2025. Exploratory analyses reconstructed paediatric coverage before 2025 under explicit assumptions. Congo was also compared with six neighbouring or sub-regional countries: Angola, Cameroon, the Central African Republic, the Democratic Republic of the Congo (DRC), Equatorial Guinea and Gabon.

### Data sources

All data came from the public WHO Global TB Programme database released with the 2026 Global TB Report (files dated 25 August 2026, repository GTB-TME/gtbreport2026) [12]. We used:

- **Notifications:** new and relapse TB cases by age group and sex, 2013–2025.
- **Country estimates:** modelled TB incidence (best estimate and 95% uncertainty interval, UI) and all-age treatment coverage, 2000–2025.
- **Age- and sex-specific estimates:** modelled incidence for 0–4, 5–14, 0–14 and ≥15 years and all ages, by sex, for 2025 only.
- **Contact investigation and preventive treatment:** household contacts evaluated, TB cases found among contacts and contacts started on TB preventive treatment (TPT), including children under 5 years.
- **Treatment outcomes by age:** treatment success in new and relapse cases aged 0–14 years.
- **HIV testing:** notified children aged 0–14 years with a documented HIV test result, and HIV-positive results.

For the demographic scenario (see Exploratory analysis below), the share of children aged 0–14 years in the Congolese population was taken from WHO population estimates for 2016–2023 (2024 data release) and extrapolated linearly to 2025.

### Definitions

Notified children were new and relapse cases aged 0–14 years. When a country reported 5– 9 and 10–14 years separately, the two groups were summed. Age reporting was considered complete when cases with known age reached at least 95% of all new and relapse notifications; country-years below this threshold were excluded.

Estimated treatment coverage was defined, following WHO, as notified new and relapse cases divided by estimated incidence in the same population [1]. The estimated notification gap was incidence minus notifications. This gap includes children who were not diagnosed, children diagnosed but not notified, and children treated outside the national programme, and it is also affected by any error in the incidence estimate. We therefore use it as an indirect indicator of the detection gap, not as a direct measure of undiagnosed TB. Negative notification gaps, arising when notifications exceeded estimated incidence (for example at the lower bound of the uncertainty interval), were set to zero for the estimation of potentially unnotified cases. When the lower bound of estimated incidence was zero, coverage at that bound is undefined and was not reported.

WHO rounds each age- and sex-specific estimate independently to two significant figures. Sub-groups therefore do not always sum to totals (for example, 1,200 boys and 1,100 girls for 2,400 children in Congo). We used the published age-group totals for both sexes as denominators, and sex-specific estimates for sex-specific coverage.

### Primary analyses (2025)

For Congo, we computed 2025 coverage by age group (0–4, 5–14, 0–14, ≥15 years) and sex, at the WHO point estimate and at both bounds of the 95% UI.

For the African Region, we computed paediatric and adult coverage for each of the 47 countries (S2 Table). Countries were excluded if age-disaggregated notifications were missing or incomplete, or if estimated paediatric incidence was under 100 cases. The latter threshold was chosen because WHO rounds small estimates to one or two significant figures: in the two countries concerned, the paediatric estimate was 2 cases and coverage ranged from 250% to 400%, so the ratio carried no usable information. A sensitivity analysis included these countries.

The main regional outcome was the number of countries in which the point estimate of paediatric coverage was below that of adult coverage, tested with a two-sided sign test. This test treats WHO point estimates as fixed and does not account for their uncertainty. We also report the median and interquartile range (IQR) of paediatric coverage, pooled coverage, the absolute difference (paediatric minus adult coverage) and the paediatric-to-adult coverage ratio, which compares relative age disparities independently of the overall coverage level. The association between adult and paediatric coverage was described by Spearman’s rank correlation coefficient, with a 95% confidence interval (CI) from 5,000 bootstrap samples and a two-sided permutation p-value (5,000 permutations), using a fixed random seed (2026). All analyses can be reproduced with a single command from the deposited archive. Sensitivity analyses, applied to the sign test, the median difference, the median ratio and the correlation, excluded (a) countries with any coverage above 100%, (b) countries whose lower UI bound for paediatric incidence was zero, (c) countries with fewer than 1,000 estimated paediatric cases and (d) Eswatini, whose age-disaggregated notifications exceeded the reported national total by 31 cases (1.1%), a discrepancy whose origin could not be independently established; a further analysis (e) removed the 100-case threshold (S3 Table).

### Secondary analysis: observed notifications, 2016–2025

We described the number of notified children in Congo by age group and their share of all new and relapse notifications. These data are directly observed and do not depend on incidence estimates.

### Exploratory analysis: reconstructed coverage, 2016–2024

WHO does not publish age-specific incidence before 2025. We reconstructed paediatric incidence by multiplying each year’s all-age incidence estimate by an assumed paediatric share. The base case applied the 2025 share for each age group (11.4% for 0–14 years in Congo). Because a constant share only shifts the level of coverage and not its shape, we added three time-varying scenarios: (i) a demographic scenario, in which the paediatric share changed in proportion to the share of children in the population (11.9% in 2016 to 11.4% in 2025); (ii) a decreasing scenario, from 14.3% in 2016 to 11.4% in 2025; and (iii) an increasing scenario, from 8.6% to 11.4%. Scenarios (ii) and (iii) correspond to a ±25% departure in 2016, chosen to bracket plausible changes. For each scenario we estimated the linear trend in coverage over 2016–2024 and compared it with the trend in WHO all-age coverage. The same base-case approach was applied to neighbouring countries (S2 Fig).

### Statistical analysis and ethics

Analyses were performed in Python 3.13 (pandas, numpy, matplotlib).

Code and data are publicly available (Zenodo, https://doi.org/10.5281/zenodo.25151115).

This ecological study was based exclusively on publicly available, aggregated national tuberculosis surveillance data and modelled epidemiological estimates from the World Health Organization. No human participants were recruited, no individual-level data were accessed, and no personally identifiable information was collected or analysed. Therefore, ethics committee approval and informed consent were not required.

## Results

### Data completeness

In Congo, age was recorded for 36% of notified cases in 2013, 39% in 2014 and 87% in 2015, and for all cases from 2016 onwards. In 2025, 39 of the 47 countries of the African Region met the inclusion criteria. Three countries (Cabo Verde, Mauritius, Seychelles) did not report age-disaggregated notifications, three (Algeria, Liberia, Mauritania) had incomplete age reporting, and two (Comoros, Sao Tome and Principe) had an estimated paediatric incidence of 2 cases (S2 Table).

### Primary analysis: Congo in 2025

In 2025, Congo notified 1,410 children and 12,978 people aged 15 years and older (Table 1). Estimated paediatric coverage was 59% at the WHO point estimate, against 72% in adults and 69% for all ages. Point estimates therefore suggested lower coverage in children than in adults (paediatric-to-adult ratio 0.81), but, given the substantial uncertainty surrounding both incidence estimates and the absence of joint uncertainty distributions, the statistical robustness of this age-specific difference could not be established. At the point estimate, about 990 children were potentially not notified. At the upper bound of the paediatric estimate, coverage was 33% and the gap about 2,890; at the lower bound (390 cases), notifications exceeded estimated incidence (raw difference −1,020), and the gap was set to zero.

**Table 1.** Notified cases, estimated incidence and estimated treatment coverage by age and sex, Republic of the Congo, 2025.

| Group | Notified | WHO incidence estimate (95% UI) | Coverage at point estimate (%) | Coverage at upper UI bound (%) |
|---|---|---|---|---|
| Children 0–4 years | 642 | 1,100 (0–3,000) | 58 | 21 |
| Children 5–14 years | 768 | 1,300 (12–2,600) | 59 | 30 |
| Boys 0–14 years | 694 | 1,200 (0–2,900) | 58 | 24 |
| Girls 0–14 years | 716 | 1,100 (0–2,600) | 65 | 28 |
| **All children 0–14 years** | **1,410** | **2,400 (390–4,300)** | **59** | **33** |
| Adults ≥15 years | 12,978 | 18,000 (7,700–29,000) | 72 | 45 |
| All ages | 14,388 | 21,000 (9,900–32,000) | 69 | 45 |

Point-estimate coverage was similar at 0–4 years (58%) and 5–14 years (59%). It was 58% in boys and 65% in girls; for the same reason, the robustness of this sex difference could not be established, and it should not be interpreted as a true sex difference.

### Primary analysis: the WHO African Region in 2025

In 33 of the 39 countries (85%), the point estimate of paediatric coverage was below that of adult coverage (sign test p < 0.001; Fig 1), with a median difference of −27 percentage points and a median paediatric-to-adult ratio of 0.67 (IQR 0.48–0.84). Median paediatric coverage was 48% (IQR 37–65%), and pooled coverage was 61% in children and 79% in adults. No country reached 90% in children. Congo ranked 14th of 39 for paediatric coverage, with a difference of −13 points and a ratio of 0.81. Including the two countries with very small paediatric estimates gave similar results (33 of 41 countries; p < 0.001).

**Fig 1.**
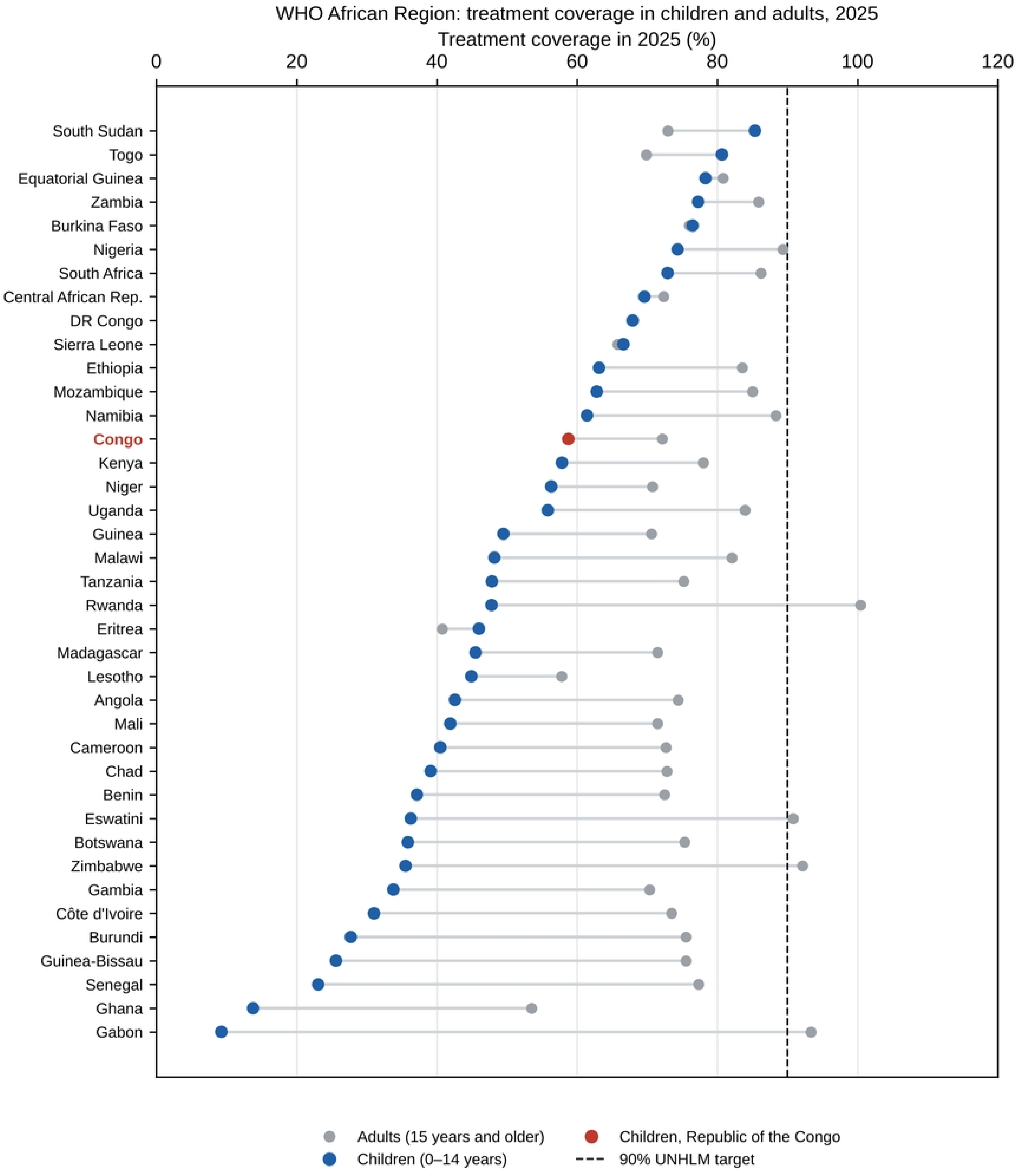
Estimated TB treatment coverage in children (0–14 years) and adults (≥15 years) in 39 countries of the WHO African Region, 2025. Countries are sorted by paediatric coverage; Congo in red. Dashed line: 90% UNHLM target.

The sign test result was stable in all sensitivity analyses: paediatric coverage was below adult coverage in 32 of 38 countries after excluding coverage above 100% or Eswatini, 24 of 28 after excluding countries with a zero lower bound, 26 of 30 among countries with at least 1,000 estimated paediatric cases, and 33 of 41 without the 100-case threshold (all p < 0.001; median ratio 0.67–0.74; S3 Table).

Paediatric coverage was not clearly associated with adult coverage (Spearman ρ = 0.04; 95% CI −0.30 to 0.37; p = 0.82; Fig 2). The confidence interval is compatible with a modest negative or positive association. Results were similar after excluding countries with coverage above 100% (ρ = 0.04, n = 38), countries with a zero lower bound for paediatric incidence (ρ = 0.13, 95% CI −0.26 to 0.49, n = 28) and countries with fewer than 1,000 estimated paediatric cases (ρ = 0.09, n = 30), or after including all 41 countries (ρ = −0.07). Several countries with adult coverage near or above 90% had paediatric coverage below 40%, including Gabon (93% vs 9%), Zimbabwe (92% vs 36%) and Eswatini (91% vs 36%).

**Fig 2.**
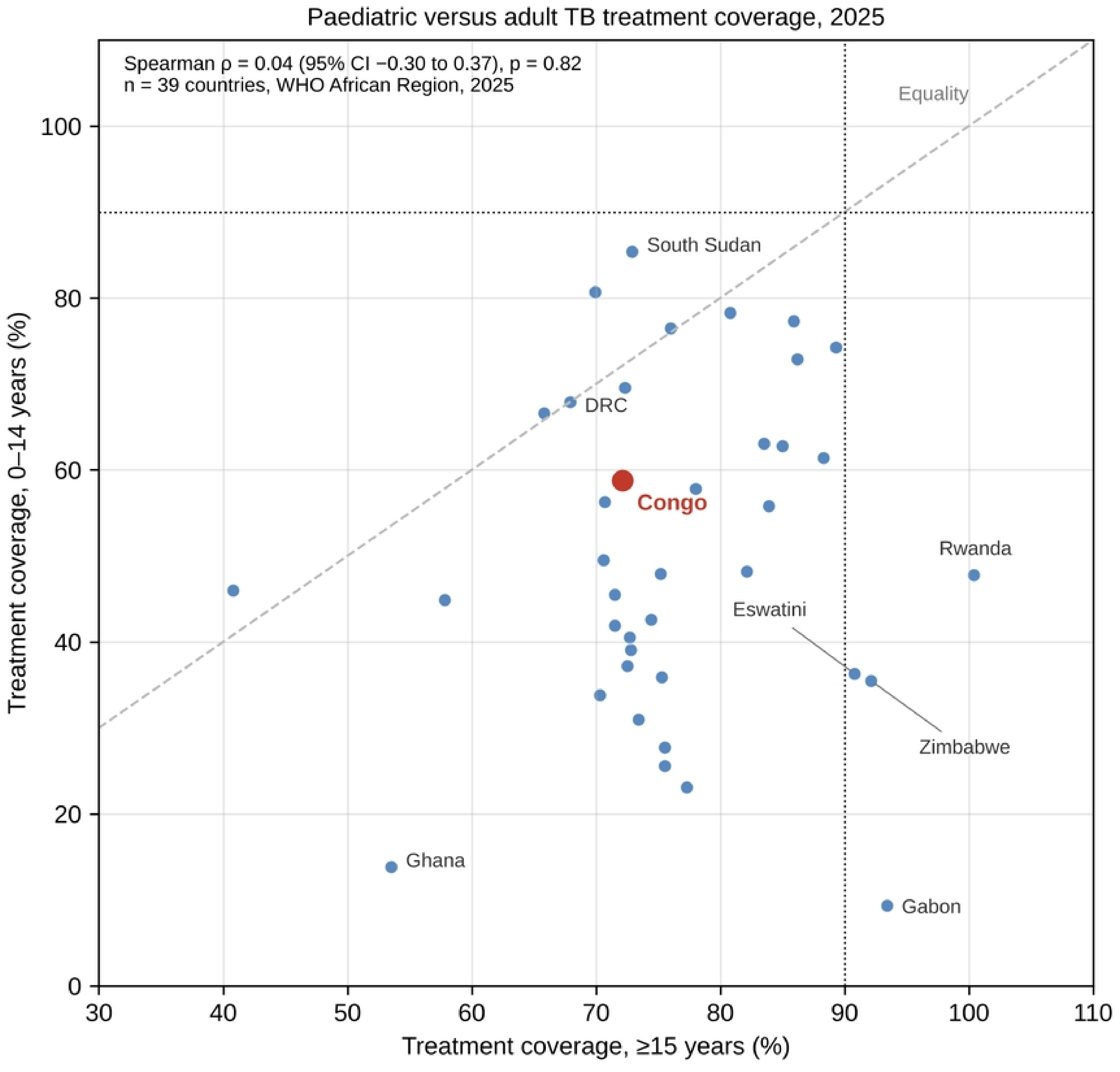
Paediatric versus adult estimated TB treatment coverage in 39 countries of the WHO African Region, 2025. Dashed diagonal: equal coverage. Dotted lines: 90% target. Values above 110% are truncated.

### Primary analysis: neighbouring countries in 2025

Among the seven countries, point estimates of paediatric coverage ranged from 9% in Gabon to 78% in Equatorial Guinea; Congo ranked fourth (Table 2). The paediatric-to-adult ratio was close to 1 in the DRC, the Central African Republic and Equatorial Guinea, 0.81 in Congo, and 0.10 in Gabon. In Angola, Cameroon and Gabon, coverage was markedly lower at 0–4 years than at 5–14 years.

**Table 2.** Paediatric TB treatment coverage in Congo and neighbouring countries, 2025.

| Country | Notified 0–14 y | WHO incidence 0–14 y (95% UI) | Coverage 0–4 y (%) | Coverage 5–14 y (%) | Coverage 0–14 y (%) | Coverage ≥15 y (%) | Ratio 0–14 y / ≥15 y |
|---|---|---|---|---|---|---|---|
| Equatorial Guinea | 188 | 240 (12–460) | 83 | 81 | 78 | 81 | 0.97 |
| Central African Republic | 2,227 | 3,200 (170–6,100) | 70 | 69 | 70 | 72 | 0.96 |
| DRC | 36,004 | 53,000 (0–107,000) | 68 | 68 | 68 | 68 | 1.00 |
| **Congo** | **1,410** | **2,400 (390–4,300)** | **58** | **59** | **59** | **72** | **0.81** |
| Angola | 7,665 | 18,000 (0–65,000) | 29 | 53 | 43 | 74 | 0.57 |
| Cameroon | 1,701 | 4,200 (0–9,500) | 25 | 56 | 40 | 73 | 0.56 |
| Gabon | 250 | 2,700 (0–6,900) | 4 | 18 | 9 | 93 | 0.10 |

Source: WHO Global TB database, 2026 release. UI, uncertainty interval.

### Secondary analysis: observed paediatric notifications in Congo, 2016–2025

Between 2016 and 2024, total new and relapse notifications in Congo rose by 28% (10,424 to 13,333), whereas paediatric notifications did not increase (1,093 to 1,053; range 877– 1,126) (Table 3, Fig 3A). Children’s share of all notifications fell from 10.5% to 7.9%, below their 11.4% share of estimated incidence in 2025. Under-five notifications ranged from 280 to 362 between 2017 and 2024. In 2025, they doubled to 642 (+101%), while notifications at 5–14 years rose by 5% (733 to 768) and children’s share of notifications returned to 9.8%.

**Fig 3.**
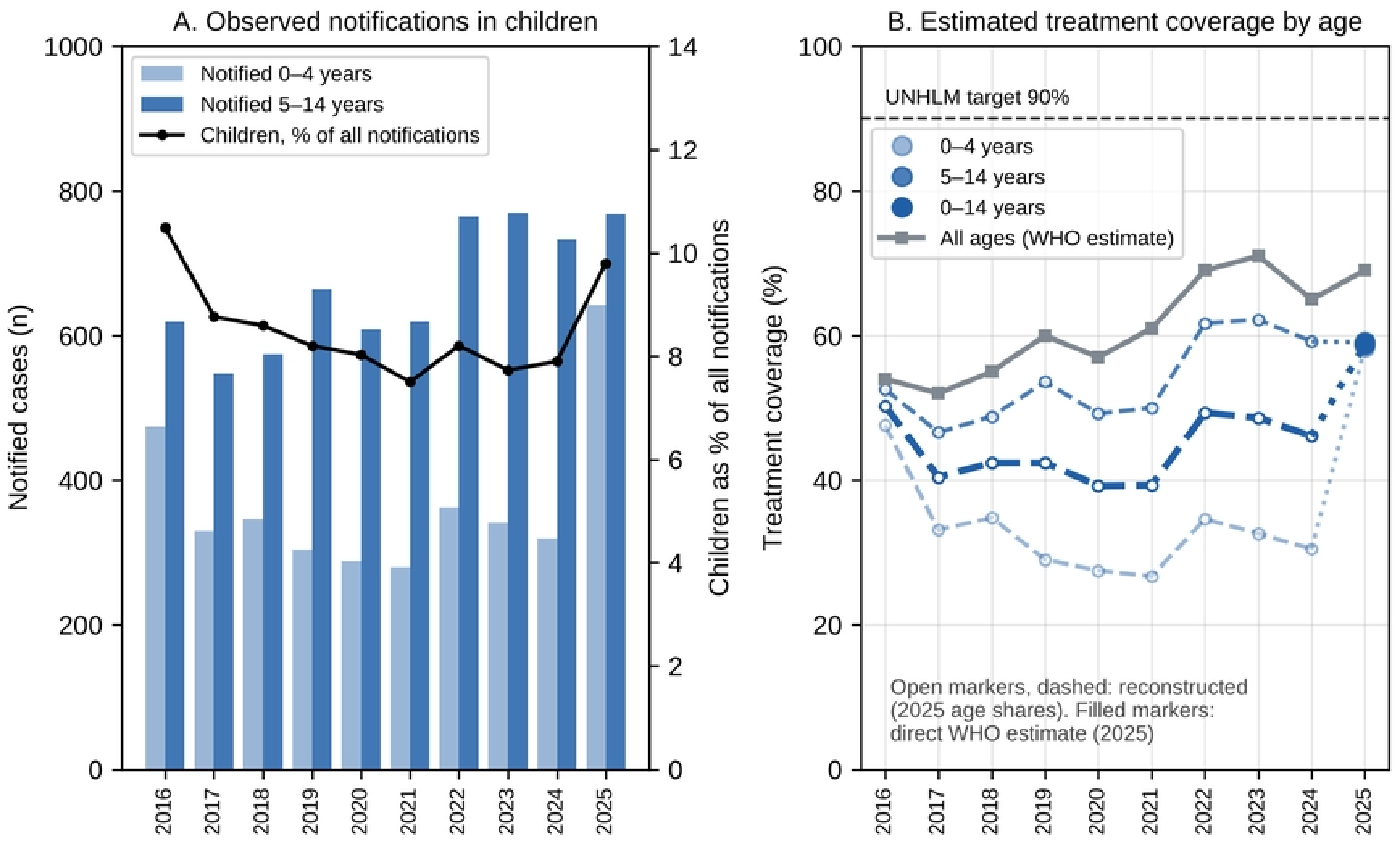
Republic of the Congo, 2016–2025. (A) Observed notifications in children by age group, and children as a percentage of all new and relapse notifications. (B) Estimated treatment coverage by age group: 2016–2024 values are reconstructed by applying 2025 age shares to WHO all-age incidence (open markers, dashed lines); 2025 values use WHO age-specific estimates (filled markers). Grey line: WHO all-age treatment coverage. Dashed horizontal line: 90% UNHLM target.

**Table 3.** Observed paediatric notifications and reconstructed treatment coverage (base case), Republic of the Congo, 2016–2025.

| Year | Notified 0–4 y | Notified 5–14 y | Notified 0–14 y | Children, % of all notifications | Coverage 0–4 y (%)* | Coverage 5–14 y (%)* | Coverage 0–14 y (%)* | All-age coverage (%) |
|---|---|---|---|---|---|---|---|---|
| 2025 | 642 | 768 | 1,410 | 9.8 | 58 | 59 | 59 | 69 |
| 2024 | 320 | 733 | 1,053 | 7.9 | 31 | 59 | 46 | 65 |
| 2023 | 341 | 770 | 1,111 | 7.7 | 33 | 62 | 49 | 71 |
| 2022 | 362 | 764 | 1,126 | 8.2 | 35 | 62 | 49 | 69 |
| 2021 | 280 | 619 | 899 | 7.5 | 27 | 50 | 39 | 61 |
| 2020 | 288 | 609 | 897 | 8.0 | 27 | 49 | 39 | 57 |
| 2019 | 304 | 664 | 968 | 8.2 | 29 | 54 | 42 | 60 |
| 2018 | 346 | 574 | 920 | 8.6 | 35 | 49 | 42 | 55 |
| 2017 | 329 | 548 | 877 | 8.8 | 33 | 47 | 40 | 52 |
| 2016 | 474 | 619 | 1,093 | 10.5 | 48 | 53 | 50 | 54 |

\*2025: WHO age-specific estimates. 2016–2024: reconstructed (exploratory) by applying 2025 age shares to WHO all-age incidence. Source: WHO Global TB database, 2026 release.

### Exploratory analysis: reconstructed coverage, 2016–2024

In the base case, reconstructed paediatric coverage in Congo stayed between 39% and 50% from 2016 to 2024, while WHO all-age coverage rose from 54% to 65% (+2.2 percentage points per year) (Table 3, Fig 3B). Under-five coverage was 27–35% from 2017 to 2024, against 47–62% at 5–14 years.

The reconstructed trend depended on the assumed share (S1 Fig and S1 Table). The annual change in paediatric coverage over 2016–2024 was +0.3 points in the base case, +0.5 in the demographic scenario, +1.3 in the decreasing-share scenario and −1.4 in the increasing-share scenario. In all four scenarios, paediatric coverage increased more slowly than all-age coverage. Reconstructed coverage in neighbouring countries is shown in S2 Fig; the Central African Republic and the DRC rose from 44% and 30% in 2016 to 70% and 68% in 2025 in the base case.

### Programme indicators in Congo

Congo began reporting household contact investigation in 2022 (Table 4). Contacts evaluated (all ages) rose from 3,175 in 2023 to 4,365 in 2025, while TB cases found among them fell from 189 (6.0% of contacts evaluated) to 36 (0.8%). Child contacts under 5 years started on TPT rose from 37 in 2020 to 1,718 in 2023, then fell to 1,377 in 2024 and 725 in 2025 (−58% since 2023). The number of eligible child contacts is not reported, so TPT coverage could not be calculated. In 2024, 905 of 1,053 notified children (86%) had a documented HIV test, of whom 64 (7.1%) were HIV-positive; the 2025 HIV data were internally inconsistent and were not used. Congo has not reported treatment outcomes for children to WHO.

**Table 4.**
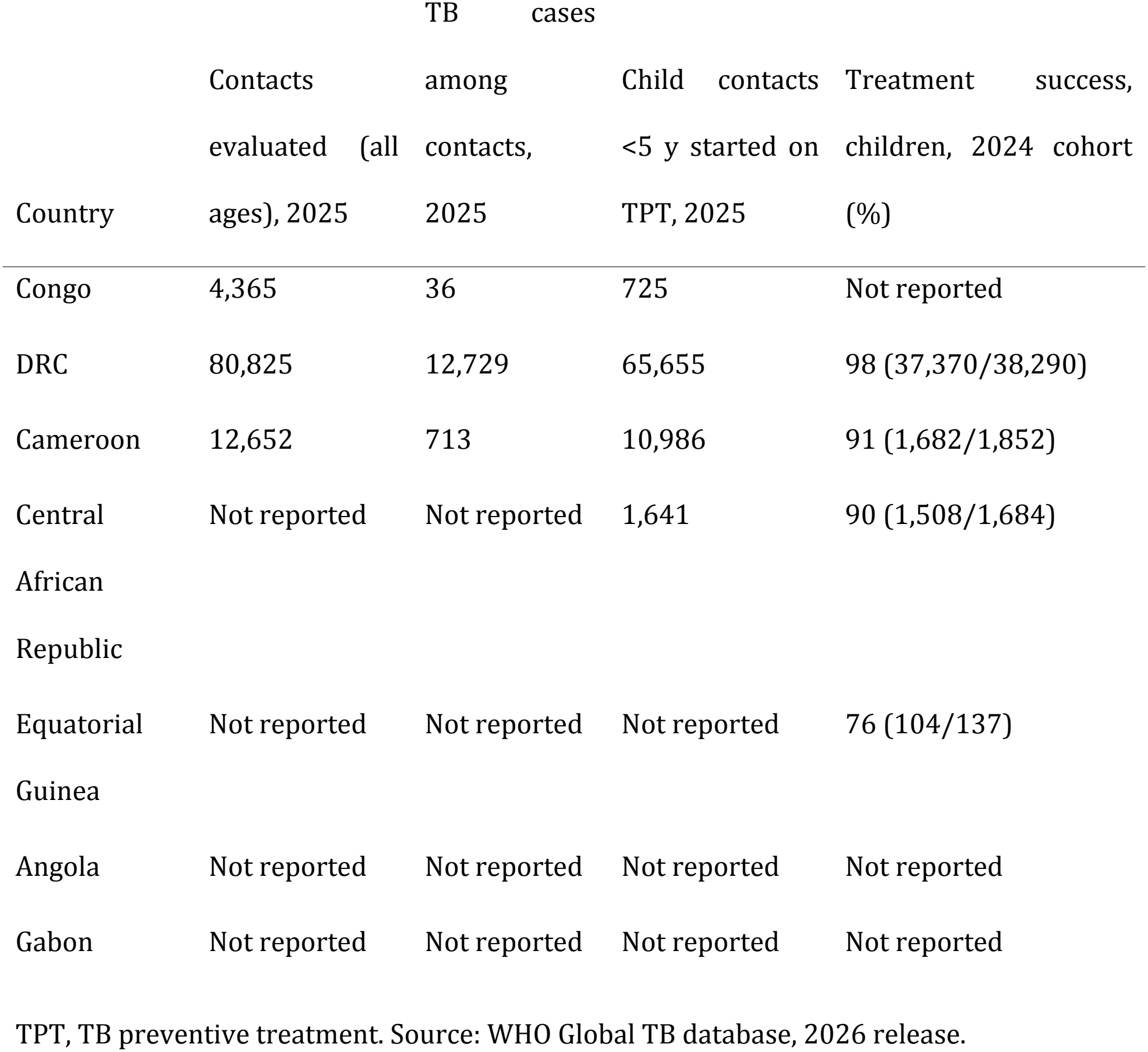
Programme indicators related to paediatric TB, Congo and neighbouring countries.

## Discussion

### Principal findings

This study shows three things. First, across 39 African countries, point estimates of paediatric coverage were below adult coverage in 85% of countries, by a median of 27 points. Second, based on WHO point estimates, around four in ten incident paediatric TB cases in Congo were not notified in 2025, and point estimates suggested lower coverage in children than in adults. Third, in Congo, the national increase in notifications between 2016 and 2024 did not extend to children, whose notifications remained flat until a sharp rise in under-fives in 2025.

These notification trends suggest, but do not prove, that national averages can conceal stagnation in paediatric case finding. Observed notifications alone are not a direct measure of programme performance: diverging trends in adults and children could, in theory, partly reflect different trends in incidence. The reconstructed coverage trends support this interpretation under a range of assumptions, but they remain conditional on modelled incidence.

### National averages mask age-specific gaps

The most robust regional finding is that children lagged behind adults in the large majority of countries. All-age treatment coverage is the main indicator used to track progress towards the UNHLM target [1, 11], and children contribute little to it. Our results indicate that a country can approach the adult target while detecting only a minority of children, as in Gabon, Zimbabwe and Eswatini. We found no clear association between adult and paediatric coverage, but the confidence interval was wide: absence of evidence of an association is not evidence of its absence, and adult coverage may carry some information. It is, however, not a sufficient proxy for children. The sign test treats WHO point estimates as fixed; given the width of the uncertainty intervals, the direction of the gap in any individual country is uncertain. Although the observed pattern was consistent across sensitivity analyses, systematic errors in age-specific incidence estimates cannot be excluded. This supports the UNHLM’s call for age-disaggregated targets and reporting [11], and the WHO roadmap’s emphasis on monitoring the paediatric cascade of care [8].

### Comparison with other studies

Our point estimates are consistent with modelling studies that found that one third to one half of children with TB are not diagnosed or not reported, with the largest gaps in under-fives [6, 7]. The pooled regional coverage of 61% in children that we computed lies within this range.

#### Age inequalities in coverage

Most studies of paediatric under-detection have estimated global or regional burden; few have compared paediatric with adult performance within the same countries. Our study adds a systematic country-level comparison and shows that the age gap is the norm in the African Region, not a feature of a few weak programmes.

#### Cascades of care

Care-cascade analyses decompose the gap between incidence and successful treatment into losses at access, diagnosis, notification and treatment [15]. For children, losses occur early: children with TB may not reach a facility, may not be evaluated for TB, or may be diagnosed in hospitals without being registered. In a South African study, only 166 of 267 children (62%) with culture-confirmed TB diagnosed in hospital were recorded in the provincial TB surveillance system: 38% of diagnosed children were therefore not registered [16]. This illustrates why a notification gap cannot be equated with under-diagnosis. Our notification gap aggregates all these losses and cannot tell them apart; paediatric cascades built from programme and hospital data would.

#### Quality of paediatric estimates

Paediatric incidence estimates are less certain than adult estimates because few countries have paediatric prevalence data, and they rely on models of infection and progression by age [6, 17, 18]. Systematic overestimation of paediatric incidence would inflate the age gap, and underestimation would reduce it. The consistency of our findings with independent modelling studies [6, 7] is reassuring, but the uncertainty of the denominators remains the main limit to country-level conclusions.

#### Programme evaluation

Programme reviews and national strategic plans generally track all-age coverage. Our results support adding disaggregated indicators: the share of children among notifications, which can be computed every year from routine notification data, and paediatric coverage and the paediatric-to-adult coverage ratio, which require age-specific incidence estimates and therefore depend on their availability [8, 17].

### What explains the gap: what the literature suggests and what remains to be verified in Congo

The literature offers several explanations for lower paediatric coverage, which our ecological data cannot test. Rapid molecular testing on sputum benefits adults first; children depend on clinical diagnosis, chest radiography, gastric aspirates or stool samples, which are rarely available in peripheral facilities [5]. Stool-based Xpert testing has acceptable accuracy in children and can be done in primary care [9]. Treatment decision algorithms allow clinicians to start treatment without bacteriological confirmation [10]. Children often present to paediatric, nutrition or HIV services, where TB may not be considered [8].

Contact investigation is the most direct route to young children with TB, who are at highest risk after household exposure [4, 13]. The fall in the apparent yield of contact investigation in Congo, from 6.0% to 0.8% between 2023 and 2025, and the halving of TPT initiations in under-fives, are concerning. These indicators concern contacts of all ages, and the number of eligible children is not reported; they therefore do not show that paediatric contact investigation worsened. They may reflect incomplete recording, changes in definitions, or genuine programme changes. Clarifying this with the national TB programme (PNLT) is a priority.

The doubling of under-five notifications in 2025 is the most encouraging finding, and it rests on observed data rather than on estimates. Possible explanations include the introduction of stool-based testing, treatment decision algorithms, paediatric training, or changes in recording and reporting. We could not verify any of these. Documenting what changed in 2025 would show whether the increase can be sustained and replicated.

### Age and sex

Under-fives were the group with the lowest reconstructed coverage for most of the period, and they had lower coverage than older children in three of the six neighbouring countries in 2025. This is consistent with the known difficulty of diagnosing TB in young children [5–7]. We found no clear sex difference in children: the point estimates favoured girls, but the uncertainty of the estimates did not allow this difference to be assessed. The absence of male predominance in notified children, unlike in adults, is consistent with the literature, in which the male excess in TB emerges in adolescence [14].

### Regional comparison

Paediatric coverage varied more than eight-fold between neighbouring countries. The Central African Republic and the DRC had paediatric coverage close to their adult coverage in 2025. The DRC reported larger absolute numbers of contact investigations and preventive treatment initiations; however, differences in population size and TB burden preclude direct comparisons of programme performance based on these counts alone. These ecological observations do not establish that contact investigation drives paediatric coverage, but they identify programmes whose practices deserve closer examination. Gabon’s very low paediatric coverage despite high adult coverage may reflect either major under-detection or a mismatch between WHO estimates and the national epidemic; it warrants specific investigation.

### Implications

For Congo, our findings support four priorities: reporting paediatric coverage and treatment outcomes routinely, alongside all-age indicators; investigating household contacts systematically, with diagnostic evaluation of symptomatic children and recording of eligible children for TPT; decentralising child-friendly diagnosis, including stool-based testing and treatment decision algorithms; and integrating TB screening into paediatric, nutrition and HIV services. At regional level, paediatric coverage should be reported as a distinct indicator in programme reviews, since adult performance is not a reliable guide.

### Strengths and limitations

This is the first assessment of paediatric TB coverage in Congo and one of few region-wide comparisons of paediatric and adult coverage. Primary analyses rely on WHO’s age-specific estimates, not on our own assumptions, and all data and code are public.

The study has important limitations. First, paediatric incidence is modelled, not measured, and its uncertainty is wide: the 2025 notification gap in Congo ranged from none to about 2,890 children. Second, our indicator is a notification gap, not a direct measure of undiagnosed TB; it cannot distinguish undiagnosed children from those diagnosed but not notified or treated outside the programme, and over-diagnosis in children would inflate coverage. Third, coverage before 2025 was reconstructed under assumptions; the level and trend of reconstructed coverage depend on them, and these results should be read as exploratory. The observed stagnation of paediatric notifications does not depend on these assumptions. Fourth, the cross-country correlation is ecological and cross-sectional, has limited power with 39 countries, and does not exclude a modest association. Fifth, programme indicators were incomplete or inconsistent in some years. Finally, the analysis is national and cannot identify sub-national gaps.

## Conclusions

Based on WHO point estimates, approximately four in ten incident paediatric TB cases in the Republic of the Congo were potentially not notified in 2025, although substantial uncertainty surrounds this estimate. Across the WHO African Region, estimated treatment coverage was lower in children than in adults in most countries, a finding that remained consistent across sensitivity analyses. National progress in TB control does not necessarily translate into equivalent progress for children. Programme evaluation should therefore extend beyond national averages and incorporate age-specific indicators, targets and interventions. In Congo, further investigation of the increase in under-five notifications in 2025 and subnational analyses using programme registers are warranted.

## Data Availability

All data underlying the findings of this study and the statistical analysis code are publicly available in the Zenodo repository at https://doi.org/10.5281/zenodo.25151115. The original data were obtained from publicly available World Health Organization (WHO) tuberculosis databases.

## Acknowledgments

Programme national de lutte contre la tuberculose (PNLT), Republic of the Congo.

The authors used Claude (Anthropic, San Francisco, CA, USA) to restructure and edit the authors’ French manuscript, translate it into English, write and check the Python verification script, improve the figures, and format the manuscript. It was used instead of professional translation and language-editing services, which were not available to the authors, whose first language is French. No data were generated by artificial intelligence: all data are publicly available WHO estimates and notifications and published national documents. The authors checked the values, tables and figures against the WHO files and national documents, revised the text, and take full responsibility for the content of the article.

## Supporting information

**S1 Fig. Reconstructed paediatric treatment coverage in Congo, 2016–2025, under four scenarios for the paediatric share of incidence.**

**S2 Fig. Reconstructed paediatric (0–14 years) TB treatment coverage in Congo and neighbouring countries, 2016–2024 (exploratory), and WHO-based estimates for 2025.**

**S1 Table. Paediatric share of incidence and reconstructed coverage by scenario, Congo, 2016–2025.**

**S2 Table. All 47 countries of the WHO African Region, 2025.** Inclusion status and reason for exclusion, notifications, incidence estimates with 95% UI, coverage in children and adults, difference and ratio.

**S3 Table. Sensitivity analyses of the regional comparison.** Number and proportion of countries with lower paediatric than adult coverage, sign test, median difference, median ratio and Spearman correlation.

## Notes

### Competing Interest Statement

The authors have declared no competing interest.

### Author Declarations

This study was based exclusively on aggregated, anonymous and publicly available data from the World Health Organization (WHO). No individual-level patient data were accessed, and no human participants were directly recruited. Therefore, institutional review board approval and informed consent were not required.

## References

1. World Health Organization. Global tuberculosis report 2026. Geneva: World Health Organization; 2026.

2. Dodd PJ, Yuen CM, Sismanidis C, Seddon JA, Jenkins HE. The global burden of tuberculosis mortality in children: a mathematical modelling study. Lancet Glob Health. 2017;5(9):e898–906.

3. Marais BJ, Gie RP, Schaaf HS, Hesseling AC, Obihara CC, Starke JJ, et al. The natural history of childhood intra-thoracic tuberculosis: a critical review of literature from the pre-chemotherapy era. Int J Tuberc Lung Dis. 2004;8(4):392–402.

4. Martinez L, Cords O, Horsburgh CR, Andrews JR; Pediatric TB Contact Studies Consortium. The risk of tuberculosis in children after close exposure: a systematic review and individual-participant meta-analysis. Lancet. 2020;395(10228):973–84.

5. World Health Organization. WHO consolidated guidelines on tuberculosis. Module 5: management of tuberculosis in children and adolescents. Geneva: World Health Organization; 2022.

6. Yerramsetti S, Cohen T, Atun R, Menzies NA. Global estimates of paediatric tuberculosis incidence in 2013–19: a mathematical modelling analysis. Lancet Glob Health. 2022;10(2):e207–15.

7. Dodd PJ, Gardiner E, Coghlan R, Seddon JA. Burden of childhood tuberculosis in 22 high-burden countries: a mathematical modelling study. Lancet Glob Health. 2014;2(8):e453–9. doi:10.1016/S2214-109X(14)70245-1

8. World Health Organization. Roadmap towards ending TB in children and adolescents, third edition. Geneva: World Health Organization; 2023.

9. MacLean E, Sulis G, Denkinger CM, Johnston JC, Pai M, Ahmad Khan F. Diagnostic accuracy of stool Xpert MTB/RIF for detection of pulmonary tuberculosis in children: a systematic review and meta-analysis. J Clin Microbiol. 2019;57(6):e02057–18.

10. Gunasekera KS, Marcy O, Muñoz J, Lopez-Varela E, Sekadde MP, Franke MF, et al. Development of treatment-decision algorithms for children evaluated for pulmonary tuberculosis: an individual participant data meta-analysis. Lancet Child Adolesc Health. 2023;7(5):336–46.

11. United Nations General Assembly. Political declaration of the high-level meeting on the fight against tuberculosis. Resolution A/RES/78/5. New York: United Nations; 2023.

12. World Health Organization Global Tuberculosis Programme. Data for the Global tuberculosis report 2026 [dataset]. GitHub repository GTB-TME/gtbreport2026; 2026. Available from: https://github.com/GTB-TME/gtbreport2026 (accessed 10 December 2026).

13. Fox GJ, Barry SE, Britton WJ, Marks GB. Contact investigation for tuberculosis: a systematic review and meta-analysis. Eur Respir J. 2013;41(1):140–56. doi:10.1183/09031936.00070812

14. Horton KC, MacPherson P, Houben RM, White RG, Corbett EL. Sex differences in tuberculosis burden and notifications in low-and middle-income countries: a systematic review and meta-analysis. PLoS Med. 2016;13(9):e1002119.

15. Subbaraman R, Nathavitharana RR, Mayer KH, Satyanarayana S, Chadha VK, Arinaminpathy N, et al. Constructing care cascades for active tuberculosis: a strategy for program monitoring and identifying gaps in quality of care. PLoS Med. 2019;16(2):e1002754. doi:10.1371/journal.pmed.1002754

16. du Preez K, Schaaf HS, Dunbar R, Swartz A, Bissell K, Enarson DA, et al. Incomplete registration and reporting of culture-confirmed childhood tuberculosis diagnosed in hospital. Public Health Action. 2011;1(1):19–24. doi:10.5588/pha.11.0010

17. Seddon JA, Jenkins HE, Liu L, Cohen T, Black RE, Vos T, et al. Counting children with tuberculosis: why numbers matter. Int J Tuberc Lung Dis. 2015;19(Suppl 1):9–16. doi:10.5588/ijtld.15.0471

18. Jenkins HE. Global burden of childhood tuberculosis. Pneumonia (Nathan). 2016;8:24. doi:10.1186/s41479-016-0018-6

